# Factors associated with advanced-stage presentation of breast cancer and community awareness in Chattogram, Bangladesh: a cross-sectional study

**DOI:** 10.64898/2026.12.28.26371638

**Authors:** Md. Rabbi Rahul, Fatematuz Zohora, Kamrun Nahar Eiti, Monoar Sayeed Pallab

## Abstract

Many women with breast cancer in Bangladesh present at an advanced stage, but stage alone does not show where time is lost between the first symptom and diagnosis. We studied factors associated with advanced-stage presentation among women attending a tertiary hospital in Chattogram, and we described breast cancer awareness and screening practices in a separate sample of community women. This cross-sectional study ran from November 2023 to January 2024. We recruited 100 women with histopathologically confirmed breast cancer consecutively and took their stage from clinical records, and we recruited 150 community women by convenience sampling from educational institutions, informal settlements and public places. Advanced stage was stage III or IV on the American Joint Committee on Cancer system. Because the patient sample was small, we used Firth penalised logistic regression with age group, education and fear of treatment, and we report adjusted odds ratios with profile-likelihood 95% confidence intervals. Community women were described but not used as controls. Seventy-three of the 100 patients (73.0%) presented at stage III or IV. The proportion rose with age, from 20 of 35 women aged 25 to 40 years (57.1%) to 30 of 33 women aged 50 years or above (90.9%). After adjustment, women with no formal or primary education had higher odds of advanced-stage presentation than women with secondary education or above (adjusted odds ratio 3.45; 95% confidence interval 1.10 to 12.00; P = 0.034). Estimates for age 50 years or above (2.81; 0.73 to 13.06) and fear of treatment (2.08; 0.77 to 5.94) were imprecise. Among community women, 80 of 150 (53.3%) did not know of a screening programme, 27 (18.0%) reported breast self-examination and 2 (1.3%) reported professional screening. Advanced-stage presentation was common and was associated with lower education in this hospital-based sample, and awareness of screening among community women was low. The study do not support causal or national conclusions. Larger multicentre studies should record diagnostic intervals and tumour subtype.

## Introduction

Breast cancer is the most commonly diagnosed cancer in women worldwide. Global estimates for 2022 recorded about 2.3 million new cases and 670,000 deaths [1,2]. The burden is not shared evenly. In low- and middle-income countries (LMICs), timely diagnosis and complete treatment are harder to reach [3-5], and five-year survival differs widely between countries [6]. A large share of women in these settings present with advanced disease, largely because organised early detection and diagnostic services are scarce [7,8].

The World Health Organization (WHO) Global Breast Cancer Initiative sets a target of more than 60% of invasive cancers diagnosed at stage I or II [9].

In Bangladesh, breast cancer is a major concern for women’s health, yet population-based cancer registration and organised screening remain limited [10,11]. Earlier reports describe late presentation and link it to poor symptom knowledge, stigma, cost, referral delays and the concentration of specialist services in a few cities [12-14]. Systematic reviews from other developing countries find the strongest evidence for lower education and lower income as contributors to patient delay [15,16], and lack of knowledge is a key barrier to screening uptake in LMICs [17]. Barriers to early presentation have also been described in other settings [18].

Stage at diagnosis is often used as a stand-in for delay, but it is an imperfect one. Delay can arise when a woman recognises a symptom, decides to seek help, reaches a clinician, is referred and is finally diagnosed, and each interval needs its own dates [19-21]. Stage also reflects how fast a tumour grows and its molecular subtype [8]. Even so, longer intervals to diagnosis and treatment are associated with poorer outcomes in breast cancer [22,23], so the stage at which women present remains worth documenting.

Few Bangladeshi studies have examined factors associated with advanced-stage presentation together with what women in the community know about early detection. This information helps in planning resource-stratified early detection, which begins with awareness and prompt clinical diagnosis before population screening is considered [24,25]. We therefore aimed to identify factors associated with advanced-stage presentation (stage III-IV versus I-II) among women with breast cancer attending a tertiary hospital in Chattogram, and to describe awareness, perceptions and screening-related practices in a separately recruited sample of community women. The community women were not used as controls in the patient analysis. We found that advanced-stage presentation was common and was most clearly associated with lower education, and that awareness of screening among community women was low.

## Materials and methods

### Study design

We carried out an analytical cross-sectional study with two components that were analysed separately: a hospital-based patient component examining advanced-stage presentation, and a community component describing knowledge, perceptions and screening-related practices.

The report follows the Strengthening the Reporting of Observational Studies in Epidemiology (STROBE) recommendations for cross-sectional studies [26,27].

### Setting and study period

Patients were recruited from the outpatient cancer unit of Chattogram Maa-Shishu O General Hospital, a tertiary referral hospital in Chattogram, Bangladesh. Community women were recruited in Chattogram from educational institutions, informal settlements near a railway station and two public markets. Data were collected from November 2023 to January 2024.

### Participants and selection

Consecutive women attending the oncology unit were invited if they were aged 25 years or above, had histopathologically confirmed breast cancer and had a stage at initial diagnosis recorded in the clinical file. Women who were too unwell to be interviewed or unable to give consent were excluded. The final patient sample comprised 100 women. Community women were enrolled by convenience sampling at the sites above (n=150). They were enrolled to describe awareness and practices and were not a conventional control group.

### Study size

The fieldwork target was informed by a single-proportion calculation and then set at 100 patients. That calculation was not designed to give adequate power for a multivariable model of advanced-stage presentation. We therefore treated the regression as exploratory, limited it to four prespecified terms and fitted it by penalised likelihood. The calculation used the single-proportion formula with an expected proportion of 5%, an absolute precision of 5% and 95% confidence, which gives about 72 women; the target was raised to 100 patients to allow for incomplete records. The community sample of 150 was a pragmatic descriptive sample.

### Data collection

A structured questionnaire was written in English, translated into Bangla, back-translated, reviewed for content and clarity, and piloted with 10 women before fieldwork. Trained interviewers conducted face-to-face interviews in Bangla. The items covered sociodemographic characteristics, awareness, perceptions, breast self-examination, professional screening, access to diagnostic facilities and concerns about care. Stage and the method of confirmation were abstracted from medical records. The questionnaire is provided as S1 File. No reliability coefficient was calculated because the main items were single discrete indicators rather than a multi-item scale.

### Outcome and variables

The outcome was advanced-stage presentation, coded 1 for American Joint Committee on Cancer (AJCC) stage III-IV and 0 for stage I-II [28]. We use this term throughout and do not interpret it as a direct measure of diagnostic delay. The predictors in the adjusted model were chosen before analysis: age group (25-40, 41-49 and 50 years or above), education (no formal or primary education versus secondary or higher) and fear of treatment (yes or no). Other variables, described or examined only in crude analyses, were household income, breast self-examination, professional screening, access to a diagnostic facility, perceived cost of treatment, stigma, difficulty in travelling and family history. Body mass index was grouped by WHO categories. Community outcomes were descriptive indicators of screening knowledge and practice.

### Bias and missing data

Consecutive recruitment of eligible patients was used to limit selection bias within the hospital, and standardised interviews with record abstraction were used to reduce measurement variability. Referral bias is nevertheless likely in a tertiary centre, and convenience recruitment limits how far the community sample can represent other women. Self-reported awareness and practice may be affected by recall and social desirability. The stage outcome and all variables in the final model were complete for all 100 patients, so we used a complete-case analysis without imputation.

### Statistical analysis

Categorical variables were summarised as frequencies and percentages. Stage was cross-tabulated by age group. Some stage-by-age cells held very few women, so the regression used the binary outcome (stage I-II versus III-IV) and we did not apply an asymptotic chi-square test across the four stages. Unadjusted associations were examined with separate logistic regression models [29]. The adjusted analysis used Firth penalised-likelihood logistic regression to reduce small-sample bias and deal with possible separation [30-32]. The model included age group, education and fear of treatment, with reference categories of 25-40 years, secondary education or higher and no fear of treatment. With 27 early-stage patients and four model parameters, there were roughly seven events of the less common outcome per parameter, which is below the usual guide of ten [33,34]; limiting the model to four terms chosen in advance, rather than selecting variables from the data, was meant to keep the estimates as stable as the sample allowed [35]. We report adjusted odds ratios (aOR), profile-likelihood 95% confidence intervals (CIs) and penalised likelihood-ratio P values. The significance threshold (alpha) was 0.05, two-sided. The unadjusted comparisons were exploratory and descriptive, so we did not correct them for multiple comparisons. We interpret P values together with interval width [36,37]. After fitting the model we checked collinearity among the three predictors with Cramér’s V and variance inflation factors.

Cramér’s V was 0.53 for age group and education, 0.24 for age group and fear of treatment, and 0.26 for education and fear of treatment, and the variance inflation factors were between 1.1 and 1.8. Interaction terms were not part of the prespecified model. In exploratory Firth likelihood-ratio tests, the age group by education term (P = 0.209) and the age group by fear of treatment term (P = 0.353) showed no clear evidence of interaction, and the education by fear of treatment term did not improve the penalised likelihood; the sample was too small to rule interactions out. Full output of the Firth model is given in S1 Table. Analyses were done in R version 4.6.1 (R Foundation for Statistical Computing, Vienna, Austria) with the logistf package version 1.26.1 [38], and figures were drawn with ggplot2 version 4.0.3.

### Ethics statement

This study was approved by the Ethical Review Board of Chattogram Veterinary and Animal Sciences University, Chattogram, Bangladesh (reference CVASU/Dir (R&E)EC/2023/351-1-7; 31 August 2023). Chattogram Maa-Shishu O General Hospital Medical College gave institutional permission for data collection (reference CMSGH/2023/4799). Verbal informed consent, as approved by the committee, was obtained from every participant before enrolment by the trained interviewers. Trained interviewers read the information statement aloud in Bangla and recorded each participant’s verbal consent on the questionnaire form before the interview began. Participation was voluntary, withdrawal did not affect care, and the analysed data were de-identified. The procedures followed the Declaration of Helsinki [39].

### Use of artificial intelligence

Perplexity (Perplexity AI) was used to assist with language editing of the manuscript and with locating published literature. It was not used to analyse data or to produce figures. The authors checked the text, the results and every reference against the original sources.

## Results

### Participants

The study included 250 women: 100 patients and 150 community women. Most came from Chattogram division, and the rest were spread across seven other divisions (Table 1). Because recruitment was hospital-based and by convenience, these distributions should not be read as nationally representative. The patients were spread almost evenly over the three age groups. Most were married and housewives (Table 2).

**Table 1.** Geographic distribution of participants by division.

| **Division** | **Patients, n (%)** | **Community women, n (%)** |
|---|---|---|
| Chattogram | 83 (83.0) | 119 (79.3) |
| Dhaka | 4 (4.0) | 7 (4.7) |
| Barishal | 2 (2.0) | 3 (2.0) |
| Khulna | 1 (1.0) | 2 (1.3) |
| Rangpur | 4 (4.0) | 6 (4.0) |
| Mymensingh | 1 (1.0) | 1 (0.7) |
| Sylhet | 1 (1.0) | 1 (0.7) |
| Rajshahi | 4 (4.0) | 11 (7.3) |

Percentages are of 100 patients and 150 community women. Recruitment was hospital-based and by convenience, so the distribution is not nationally representative.

**Table 2.** Characteristics of breast cancer patients (n = 100).

| **Characteristic** | **Category** | **n (%)** |
|---|---|---|
| Age (y) | 25-40 | 35 (35.0) |
|  | 41-49 | 32 (32.0) |
|  | ≥50 | 33 (33.0) |
| Education | No formal education | 25 (25.0) |
|  | Primary | 22 (22.0) |
|  | High school | 40 (40.0) |
|  | Graduate | 13 (13.0) |
| Marital status | Unmarried | 5 (5.0) |
|  | Married | 95 (95.0) |
| Occupation | Student | 6 (6.0) |
|  | Housewife | 76 (76.0) |
|  | Industry worker | 8 (8.0) |
|  | Service holder | 10 (10.0) |
| Body mass index (kg/m<sup>2</sup>) | <18.5 | 4 (4.0) |
|  | 18.5-24.9 | 61 (61.0) |
|  | 25.0-29.9 | 18 (18.0) |
|  | ≥30.0 | 17 (17.0) |
| Walking time (min/d) | 0 | 19 (19.0) |
|  | 1-30 | 67 (67.0) |
|  | 31-60 | 14 (14.0) |
| Monthly household income (BDT) | ≤10,000 | 38 (38.0) |
|  | 10,001-20,000 | 46 (46.0) |
|  | >20,000 | 16 (16.0) |

BDT, Bangladeshi taka. Body mass index (kg/m<sup>2</sup>) is grouped by World Health Organization categories. Walking time is in minutes per day.

### Stage at presentation

Almost three quarters of patients (73 of 100; 73.0%) presented with advanced-stage disease (Fig 1). The proportion rose with age, from 20 of 35 (57.1%) among women aged 25-40 years to 23 of 32 (71.9%) at 41-49 years and 30 of 33 (90.9%) at 50 years or above.

**Fig 1.**
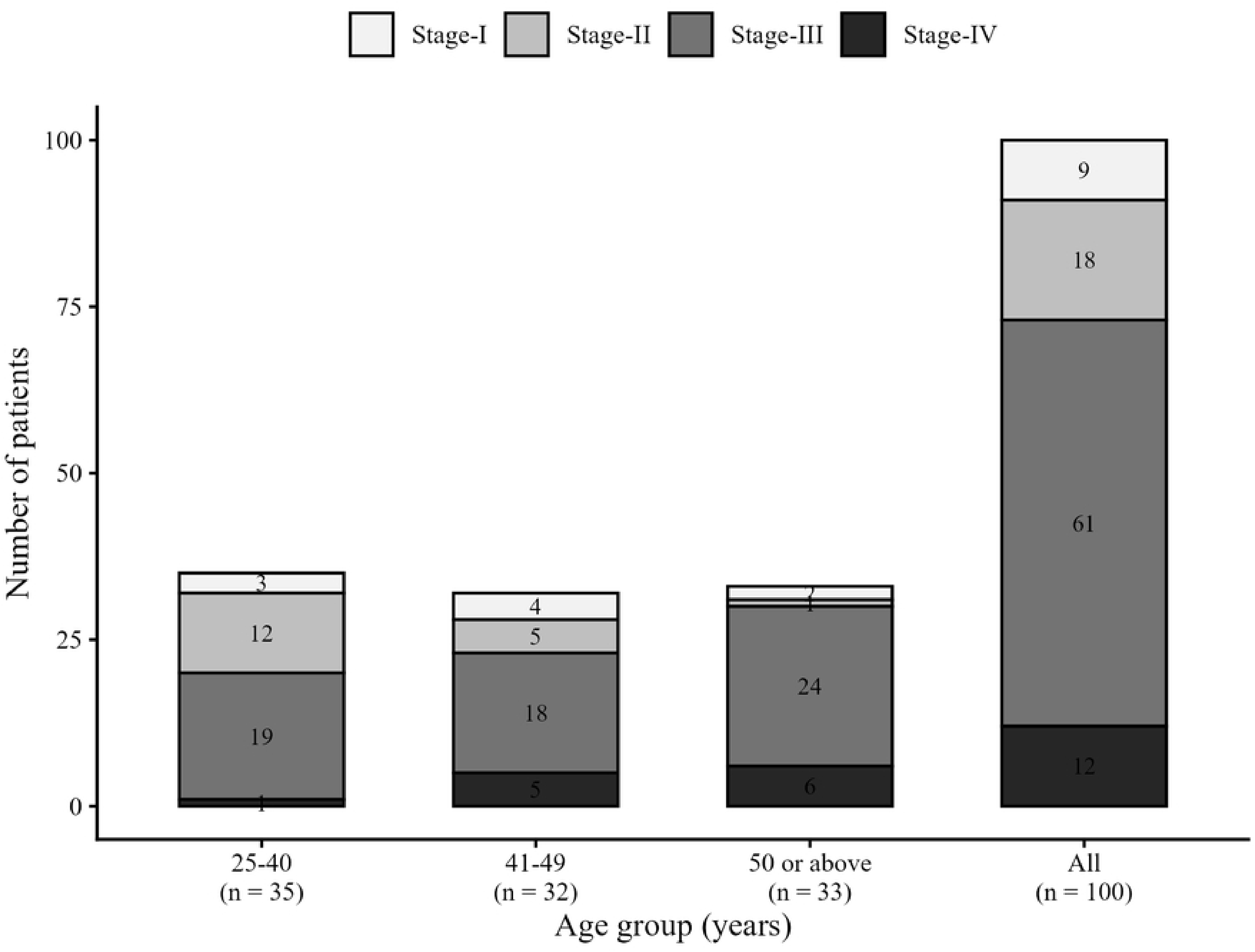
Stage of breast cancer at presentation by age group. Stacked bars show the number of patients at each American Joint Committee on Cancer stage (I to IV) within each age group (n = 100). The last bar shows all patients combined.

### Awareness and practices

Among the 150 community women, 80 (53.3%) did not know of a breast cancer screening programme, 27 (18.0%) reported breast self-examination and only 2 (1.3%) reported professional screening; 106 (70.7%) had not heard of mammography (Table 3). These figures describe this convenience sample and are not population prevalence estimates. Among patients, 23 (23.0%) reported breast self-examination before diagnosis and 20 (20.0%) professional screening. Ninety-one patients (91.0%) considered treatment costly; as this was measured after diagnosis, we did not treat it as a cause of stage at presentation.

**Table 3.** Awareness, perceptions and practices among patients (n = 100) and community women (n = 150).

| **Item (answered yes)** | **Patients, n (%)** | **Community women, n (%)** |
|---|---|---|
| Knows of a screening programme | 42 (42.0) | 70 (46.7) |
| Performs breast self-examination | 23 (23.0) | 27 (18.0) |
| Believes screening reduces disease burden | 33 (33.0) | 73 (48.7) |
| Has had professional screening | 20 (20.0) | 2 (1.3) |
| Has heard of mammography | – | 44 (29.3) |
| Reports family history of breast cancer | 66 (66.0) | 29 (19.3) |
| Perceives breast cancer as a social stigma | 34 (34.0) | 6 (4.0) |
| Has access to a diagnostic facility | 71 (71.0) | – |
| Considers treatment costly | 91 (91.0) | – |

A dash means the item was not recorded for that group. Percentages are of 100 patients and 150 community women. Community figures describe a convenience sample and are not population estimates.

### Factors associated with advanced stage

In crude analyses, age 50 years or above, no formal or primary education and fear of treatment were associated with higher odds of advanced-stage presentation; the other crude estimates were imprecise and their CIs included 1 (Table 4 and Fig 2). In the Firth model, no formal or primary education remained associated with higher odds than secondary education or above (adjusted odds ratio, aOR 3.45; 95% CI 1.10-12.00; P = 0.034; full model output in S1 Table). The aOR for age 41-49 years was 1.00 (95% CI 0.32-3.12; P = 0.999) and for age 50 years or above 2.81 (95% CI 0.73-13.06; P = 0.136), both against 25-40 years. Fear of treatment had an aOR of 2.08 (95% CI 0.77-5.94; P = 0.149). The wide intervals show that precision was limited. Age and education were associated: 4 of 35 women aged 25-40 years, 19 of 32 aged 41-49 years and 24 of 33 aged 50 years or above had no formal or primary education, which may explain why the estimate for age fell after adjustment.

**Fig 2.**
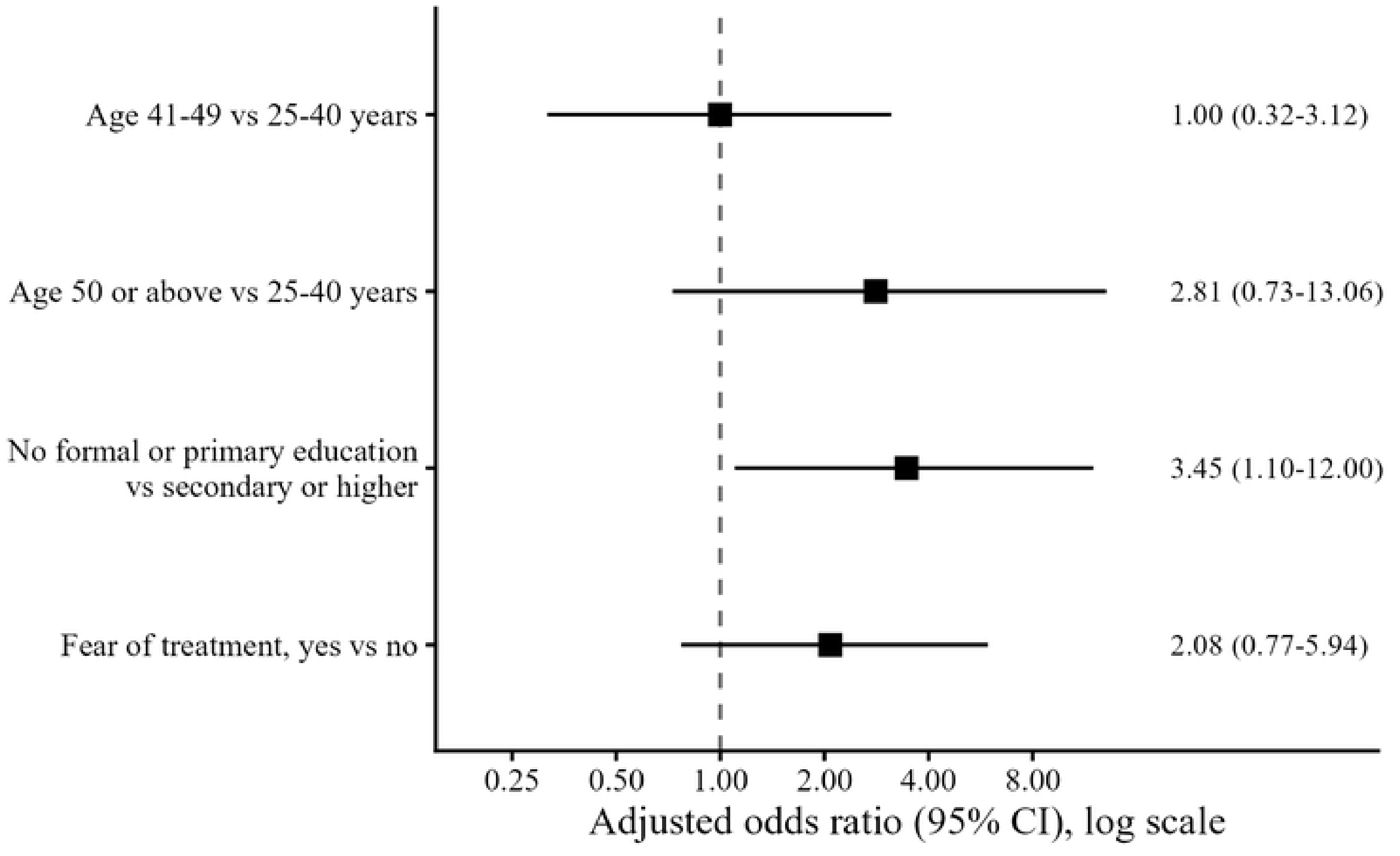
Adjusted odds ratios for advanced-stage presentation. Squares show adjusted odds ratios from the Firth model and horizontal lines show profile-likelihood 95% confidence intervals (CI). The dashed vertical line marks an odds ratio of 1. The horizontal axis is on a log scale.

**Table 4.** Crude and adjusted odds ratios for advanced-stage (III-IV) presentation among patients (n = 100).

| **Comparison** | **Crude OR (95% CI)** | **P** | **Adjusted OR (95% CI)\*** | **P** |
|---|---|---|---|---|
| Age 41-49 y vs 25-40 y | 1.92 (0.69-5.32) | 0.212 | 1.00 (0.32-3.12) | 0.999 |
| Age ≥50 y vs 25-40 y | 7.50 (1.92-29.29) | 0.004 | 2.81 (0.73-13.06) | 0.136 |
| No formal/primary education vs secondary or higher | 5.96 (2.03-17.49) | 0.001 | 3.45 (1.10-12.00) | 0.034 |
| Fear of treatment, yes vs no | 3.28 (1.24-8.70) | 0.017 | 2.08 (0.77-5.94) | 0.149 |
| Household income ≤20,000 vs >20,000 BDT | 0.58 (0.15-2.21) | 0.422 | – | – |
| No breast self-examination vs yes | 1.25 (0.45-3.47) | 0.673 | – | – |
| No professional screening vs yes | 1.62 (0.57-4.61) | 0.370 | – | – |
| No access to diagnostic facility vs yes | 1.61 (0.57-4.52) | 0.366 | – | – |
| Treatment considered costly, yes vs no | 0.75 (0.15-3.88) | 0.736 | – | – |
| Stigma, yes vs no | 0.83 (0.33-2.09) | 0.697 | – | – |
| Difficulty in travelling, yes vs no | 1.36 (0.56-3.30) | 0.500 | – | – |
| Family history, yes vs no | 0.96 (0.38-2.44) | 0.932 | – | – |

OR, odds ratio; CI, confidence interval; BDT, Bangladeshi taka.
\*Firth penalised logistic regression with profile-likelihood confidence intervals, including age group, education and fear of treatment; P values are from penalised likelihood-ratio tests. A dash means the variable was not in the adjusted model.

## Discussion

### Principal findings

Almost three in four women in this tertiary-hospital sample presented with stage III-IV breast cancer. After adjustment, no formal or primary education was associated with advanced-stage presentation. Point estimates for age 50 years or above and for fear of treatment were above 1, but their intervals included the null. In the community sample, awareness of screening was low and professional screening was almost absent.

### Strengths and limitations

The study has strengths: stage was taken from clinical records, patients were recruited consecutively, the patient and community components were kept apart in the analysis, and Firth penalisation was used because the sample was modest, with crude and adjusted estimates reported with confidence intervals. It also has clear limits. The cross-sectional design rules out causal inference. A single tertiary centre invites referral bias, and the community sample was recruited by convenience from mixed urban sites. Awareness and practices were self-reported. The patient sample was not powered for multivariable analysis, and the roughly seven early-stage events per model parameter, together with the wide intervals, mean that the estimates are imprecise and could change in a larger sample.

Penalisation does not remove residual confounding. We had no dates for symptom onset, first consultation or diagnosis, and no oestrogen receptor, progesterone receptor or HER2 results, so stage cannot separate behavioural or health-system delay from aggressive tumour biology. Perceived cost was recorded after diagnosis and cannot be placed before stage in time.

Family history was reported by two thirds of patients, a high figure that may reflect how the question was worded and recalled.

### Comparison with other studies

The high proportion of advanced-stage disease agrees with earlier Bangladeshi reports of late presentation [11,12]. The association with education is in line with systematic review evidence that lower education and income contribute to patient delay in developing countries [15], and with the finding that education and knowledge go together in screening uptake in LMICs [17]. Education may influence how a woman interprets a symptom, how she finds her way through referral, and whether she can obtain a diagnostic work-up. The age gradient was clear in the raw proportions but weakened after adjustment, and the same was true of fear of treatment; larger samples are needed to learn whether these associations persist and by what route they act. The low awareness and very low professional screening among community women resemble what has been reported from other LMICs [7,17].

### Implications and generalisability

These findings come from one hospital and a convenience community sample, so they cannot be generalised to Bangladesh as a whole. They support practical measures that begin with symptom awareness, prompt clinical evaluation and affordable diagnostic services, which is the first step of phased early detection in resource-limited settings, rather than a call for routine mammography in all women [25,40]. Modelling work suggests that better detection can bring substantial benefit where advanced-stage presentation is common, even without mammographic screening [41]. Future multicentre studies should measure patient, diagnostic and treatment intervals directly, record tumour subtype, and use samples large enough for stable adjusted estimates. Until then, the main conclusion is that advanced-stage presentation was common and was associated with lower education in this sample, and that community awareness of screening was low.

## Conclusions

Advanced-stage presentation was common among women with breast cancer attending this tertiary hospital in Chattogram, and lower education was the factor most clearly associated with it. Estimates for age and fear of treatment were too imprecise to interpret firmly.

Awareness of screening was low and professional screening almost absent among community women. These findings support breast-health education and affordable diagnostic pathways, and they call for larger multicentre studies that measure diagnostic intervals and tumour subtype before any causal or national conclusion is drawn.

## Data Availability

The de-identified patient-level data for the 100 breast cancer patients and 150 community women, the data dictionaries and the R analysis code are available in Zenodo at https://doi.org/10.5281/zenodo.25514683. The questionnaire is provided as S1 File.

## Acknowledgments

The authors thank all the participants and the oncology and administrative staff of Chattogram Maa-Shishu O General Hospital Medical College for their support.

## Supporting information

**S1 File. Questionnaire**. English and Bangla versions of the structured questionnaire.

**S1 Table. Full output of the Firth logistic regression model**. Estimated coefficients, standard errors, odds ratios, 95% profile-likelihood confidence intervals and P values for all model terms, with measures of fit.

